# Mechanical Thrombectomy for Large Vessel Occlusion in Patients with Active or Remote Cancer: A Single-Center Descriptive Analysis

**DOI:** 10.64898/2026.11.29.26369237

**Authors:** Eti Muharremi, Oasima Muner, Anisa Isufi, Danny Moukabri, Melody Lee Yu, Angelica D’Souza, Anika Pruthi, Jane Khalife, Danielle Bazer

**Affiliations:** Department of Neurology, Cooper Neurological Institute, Camden NJ; Cooper Medical School of Rowan University, Camden, NJ

**Keywords:** mechanical thrombectomy, large vessel occlusion, cancer-associated stroke, active malignancy, functional outcome, mortality

## Abstract

**Introduction:** Whether active versus remote cancer influences outcomes after endovascular thrombectomy for large vessel occlusion (LVO) stroke remains incompletely characterized. We compared outcomes between patients with active and remote malignancy in a single-center cohort.

**Methods:** We retrospectively studied all patients with a history of malignancy who underwent thrombectomy for acute LVO stroke at our institution between June 2024 and January 2026. Active cancer was defined as diagnosis within one year, ongoing treatment, or recurrent/metastatic disease; remote cancer as prior malignancy without active disease. The primary outcome was 90-day modified Rankin Scale (mRS) 0–2. Secondary outcomes were 90-day mRS distribution, successful reperfusion (TICI 2b–3), and length of stay. Safety outcomes were intracranial hemorrhage (ICH) and 90-day mortality. Groups were compared using the Mann-Whitney U and Fisher’s exact tests.

**Results:** Of 43 patients, 22 (51.2%) had active cancer, 14 (63.6%) of them metastatic, and 21 (48.8%) had remote cancer. Median age (70.0 vs. 76.0 years) and admission NIHSS (12.0 vs. 14.0) were similar; tenecteplase was given less often with active cancer (9.1% vs. 38.1%; p = 0.034). mRS 0–2 was achieved by 23.8% versus 33.3% (p = 0.734). Median 90-day mRS (6.0 vs. 4.0; p = 0.126), successful reperfusion (85.7% vs. 81.0%; p = 1.000), and length of stay (7.5 vs. 11.0 days; p = 0.488) did not differ significantly. Ninety-day mortality was 57.1% versus 23.8% (OR 4.11, 95% CI 0.96–20.24; p = 0.058), and ICH occurred in 18.2% versus 9.5% (p = 0.664). All six patients with active gastrointestinal adenocarcinoma and available follow-up died.

**Conclusions:** Functional outcome after thrombectomy did not differ significantly between active and remote cancer. Ninety-day mortality was numerically higher with active cancer, particularly gastrointestinal adenocarcinoma, but did not reach significance in this small cohort. Cancer status should inform shared decision-making with patients and families.

## Introduction

Stroke and cancer represent two of the leading causes of morbidity and mortality worldwide, and their intersection poses unique clinical challenges. Large vessel occlusion (LVO) ischemic stroke is among the most devastating neurological emergencies, and mechanical thrombectomy has emerged as the standard of care for eligible patients, offering substantial improvements in functional outcomes. However, patients with a history of malignancy, whether remote or active, represent a particularly complex subpopulation that has historically been underrepresented in landmark thrombectomy trials, leaving clinicians with limited evidence to guide decision-making. Among cancer patients, the standardized mortality ratio for fatal stroke is more than double that of the general population, underscoring the heightened cerebrovascular risk conferred by malignancy. [1]

Cancer-associated stroke is a well-recognized but incompletely understood phenomenon. Malignancy can induce hypercoagulability through tumor cell activation of platelets, generation of thrombin, and expression of tissue factor, resulting in tumor cell-induced platelet aggregation. [2] Beyond these biological mechanisms, cancer-directed therapies, increased psychological stress after diagnosis, and shared risk factors such as atrial fibrillation and tobacco use may all contribute synergistically to the elevated cerebrovascular risk observed in this population. [3] Notably, patients with active malignancy undergoing mechanical thrombectomy have demonstrated significantly higher rates of symptomatic intracranial hemorrhage compared to controls. [4] In a nationwide analysis of over 40,000 LVO patients treated with mechanical thrombectomy, those with metastatic cancer had higher overall disease severity and greater rates of infectious and thrombotic complications, though thrombectomy still resulted in survival with good outcome in a meaningful proportion of patients. [5]

To date, there are limited prospective or large retrospective data specifically examining the safety and outcomes of mechanical thrombectomy in patients with LVO stroke in the setting of active or prior malignancy. To address this gap, we conducted a retrospective study evaluating a cohort of patients with a history of cancer, either active or remote, who underwent mechanical thrombectomy at our institution for LVO ischemic stroke. We compared functional, procedural, and safety outcomes between patients with active and remote malignancy. Our aim is to provide a detailed characterization of this understudied population and lay the groundwork for future comparative and outcomes-focused investigations.

## Methods

### Study Design

This was a single-center, retrospective study conducted at Cooper University Hospital. Institutional Review Board (IRB) approval was obtained prior to data collection and analysis. We retrospectively reviewed the medical records of all patients who underwent mechanical thrombectomy for acute ischemic stroke due to large vessel occlusion (LVO) between June 2024 and January 2026 and who carried a diagnosis of either active cancer or a remote history of malignancy at the time of their stroke presentation.

### Patient Selection

Patients were identified through retrospective chart review of the institutional thrombectomy database. Inclusion criteria were: (1) age ≥ 18 years; (2) acute ischemic stroke due to LVO confirmed on computed tomographic angiography (CTA); (3) treatment with mechanical thrombectomy at our center; and (4) a documented history of active or prior malignancy.

Patients were excluded if oncologic history could not be verified through available medical records or if follow-up data were insufficient to determine 90-day functional outcome. Active cancer was defined as a malignancy diagnosed within the year preceding the stroke, currently under treatment, or classified as recurrent, metastatic, or inoperable at the time of stroke presentation. Remote cancer was defined as a prior malignancy meeting none of these criteria, and by definition, these patients were not receiving disease-directed therapy at the time of stroke.

### Outcomes

The primary outcome was favorable functional outcome, defined as a modified Rankin Scale (mRS) score of 0–2 at 90 days. Secondary outcomes were the distribution of 90-day mRS scores, successful angiographic reperfusion, defined as a final Thrombolysis in Cerebral Infarction (TICI) score of 2b or greater, and hospital length of stay. Safety outcomes were intracranial hemorrhage (ICH) and 90-day mortality (mRS 6). ICH was defined as any intracranial hemorrhage identified on post-procedural neuroimaging; hemorrhage subtype and symptomatic status were not systematically recorded.

### Data Collection

Clinical, oncologic, and procedural data were extracted from the electronic medical record. The following variables were collected for each patient: age at time of stroke, cancer history (active vs. remote), timing of active cancer diagnosis relative to stroke, cancer type (solid vs. hematologic), presence of metastatic disease and disease staging, current cancer-directed therapy at time of stroke, prior chemotherapy, prior radiation therapy, prior immunotherapy, platelet count at presentation, use of antiplatelet or anticoagulation therapy prior to presentation, occluded vessel, NIHSS score at presentation and prior to discharge, administration of TNK, time of last known well and of groin puncture, TICI reperfusion grade, number of thrombectomy passes, use of a stent retriever, occurrence of ICH, length of hospital stay, and 90-day mRS score. Inflammatory markers were obtained in only one patient and were therefore not analyzed.

### Statistical Analysis

Descriptive statistics were used to summarize the study cohort. Continuous variables are reported as medians with interquartile range (IQR). Categorical variables are reported as frequencies and percentages. All statistical analyses were performed using Python (version 3.12; Python Software Foundation). Comparisons between the active and remote cancer groups were performed using the Mann-Whitney U test for continuous and ordinal variables and Fisher’s exact test for categorical variables, given the non-normal distribution of several variables and the small sample size. A two-tailed p-value of less than 0.05 was considered statistically significant. Odds ratios (ORs) with exact 95% confidence intervals (CIs) were calculated for the primary and safety outcomes. Because hospital arrival times were not recorded, time from last known well to groin puncture was used as a surrogate for presentation within the thrombolysis window; in a post hoc analysis, TNK use was compared between groups among patients who underwent groin puncture within 6 hours of last known well, a threshold chosen to allow for the interval between thrombolysis within the 4.5-hour window and puncture. No imputation was performed for missing data; analyses were conducted on available cases, and cancer-directed therapies not documented in the medical record were considered absent. Given the descriptive and hypothesis-generating nature of this study, no corrections for multiple comparisons were applied.

## Results

### Study Population

A total of 44 patients with a documented history of malignancy who underwent mechanical thrombectomy at Cooper University Hospital between June 2024 and January 2026 were identified; one patient whose only tumor history was a meningioma was excluded, leaving 43 patients for analysis. Of these, 22 patients (51.2%) carried a diagnosis of active cancer at the time of their ischemic stroke, while 21 patients (48.8%) had a remote cancer history with no evidence of active malignancy at the time of presentation. Baseline demographic and cancer-related characteristics are summarized in Table 1, and procedural and outcome data are presented in Table 2.

**Table 1.** Baseline Demographic and Cancer Characteristics by Malignancy Status. Data presented as median (IQR) or n (%). p-values from Mann-Whitney U test for continuous variables and Fisher’s exact test for categorical variables. IQR = interquartile range; ICA = internal carotid artery; NIHSS = National Institutes of Health Stroke Scale. Proximal occlusion denominators include one patient without a discrete occlusion site. Prior immunotherapy includes immunomodulatory agents and monoclonal antibodies. *p < 0.05; **p < 0.001.

| Variable | Total (N = 43) | Active Cancer (n = 22) | Remote Cancer (n = 21) | *p*-value |
|---|---|---|---|---|
| Demographics |  |  |  |  |
| Age at stroke, years — median (IQR) | 74.0 (62.5–80.5) | 70.0 (58.2–79.8) | 76.0 (69.0–82.0) | 0.135 |
| Cancer Characteristics |  |  |  |  |
| Solid tumor malignancy — n (%) | 39 (90.7) | 18 (81.8) | 21 (100.0) | 0.108 |
| Hematologic malignancy — n (%) | 4 (9.3) | 4 (18.2) | 0 (0.0) | 0.108 |
| Metastatic disease — n (%) | 14 (32.6) | 14 (63.6) | 0 (0.0) | <0.001** |
| Prior chemotherapy — n (%) | 15 (34.9) | 8 (36.4) | 7 (33.3) | 1.000 |
| History of radiation therapy — n (%) | 18 (41.9) | 7 (31.8) | 11 (52.4) | 0.223 |
| Prior immunotherapy — n (%) | 5 (11.6) | 5 (22.7) | 0 (0.0) | 0.049* |
| Stroke Presentation |  |  |  |  |
| NIHSS on presentation — median (IQR) | 12.0 (7.5–18.5) | 12.0 (6.0–15.0) | 14.0 (9.0–21.0) | 0.155 |
| Posterior circulation occlusion — n (%) | 5 (11.6) | 3 (13.6) | 2 (9.5) | 1.000 |
| Proximal occlusion (ICA, M1, basilar) — n (%) | 25 (58.1) | 11 (50.0) | 14 (66.7) | 0.358 |
| ICA occlusion — n (%) | 8 (18.6) | 4 (18.2) | 4 (19.0) | 1.000 |
| Platelet count (×10<sup>3</sup>/µL) — median (IQR) | 210.0 (156.5–252.0) | 166.0 (134.2–232.8) | 227.0 (196.0–269.0) | 0.045* |
| Antithrombotic therapy at presentation — n (%) | 20 (46.5) | 10 (45.5) | 10 (47.6) | 1.000 |

**Table 2.** Procedural Characteristics and Primary, Secondary, and Safety Outcomes by Malignancy Status. Data presented as median (IQR) or n (%). p-values from Mann-Whitney U test for continuous and ordinal variables and Fisher’s exact test for categorical variables. †Excludes 3 patients in whom no pass was attempted and 1 with the number of passes not documented (n = 39). ‡Among 42 patients with 90-day follow-up (active cancer, n = 21). §Among 42 patients with a documented final TICI grade (active cancer, n = 21). ‖Among 34 patients with a documented last-known-well time (active cancer, n = 17). TNK = tenecteplase; TICI = Thrombolysis in Cerebral Infarction; ICH = intracranial hemorrhage; mRS = modified Rankin Scale. *p < 0.05.

| Variable | Total (N = 43) | Active Cancer (n = 22) | Remote Cancer (n = 21) | *p*-value |
|---|---|---|---|---|
| Thrombolysis and Thrombectomy Procedure |  |  |  |  |
| TNK administered — n (%) | 10 (23.3) | 2 (9.1) | 8 (38.1) | 0.034* |
| Last known well to groin puncture, h — median (IQR)‖ | 5.2 (3.1–13.3) | 7.8 (4.2–10.1) | 4.6 (2.7–15.5) | 0.389 |
| Stentriever used — n (%) | 18 (41.9) | 12 (54.5) | 6 (28.6) | 0.124 |
| Number of passes — median (IQR)† | 2.0 (1.0–3.0) | 2.5 (1.0–4.0) | 2.0 (1.0–2.0) | 0.101 |
| Primary Outcome |  |  |  |  |
| Favorable outcome (90-day mRS 0–2) — n (%)‡ | 12 (28.6) | 5 (23.8) | 7 (33.3) | 0.734 |
| Secondary Outcomes |  |  |  |  |
| 90-day mRS — median (IQR)‡ | 4.0 (2.0–6.0) | 6.0 (3.0–6.0) | 4.0 (2.0–5.0) | 0.126 |
| *mRS 0 (no symptoms)* | 4 (9.5) | 1 (4.8) | 3 (14.3) |  |
| *mRS 1 (no significant disability)* | 4 (9.5) | 2 (9.5) | 2 (9.5) |  |
| *mRS 2 (slight disability)* | 4 (9.5) | 2 (9.5) | 2 (9.5) |  |
| *mRS 3 (moderate disability)* | 3 (7.1) | 2 (9.5) | 1 (4.8) |  |
| *mRS 4 (moderately severe disability)* | 7 (16.7) | 2 (9.5) | 5 (23.8) |  |
| *mRS 5 (severe disability)* | 3 (7.1) | 0 (0.0) | 3 (14.3) |  |
| *mRS 6 (death)* | 17 (40.5) | 12 (57.1) | 5 (23.8) |  |
| Successful reperfusion (TICI 2b–3) — n (%)§ | 35 (83.3) | 18 (85.7) | 17 (81.0) | 1.000 |
| *TICI 0* | 4 (9.5) | 2 (9.5) | 2 (9.5) |  |
| *TICI 1* | 1 (2.4) | 0 (0.0) | 1 (4.8) |  |
| *TICI 2a* | 2 (4.8) | 1 (4.8) | 1 (4.8) |  |
| *TICI 2b* | 11 (26.2) | 7 (33.3) | 4 (19.0) |  |
| *TICI 2c* | 11 (26.2) | 5 (23.8) | 6 (28.6) |  |
| *TICI 3* | 13 (31.0) | 6 (28.6) | 7 (33.3) |  |
| Hospital length of stay, days — median (IQR) | 9.0 (4.5–15.0) | 7.5 (4.2–14.8) | 11.0 (5.0–18.0) | 0.488 |
| Safety Outcomes |  |  |  |  |
| Intracranial hemorrhage — n (%) | 6 (14.0) | 4 (18.2) | 2 (9.5) | 0.664 |
| 90-day mortality (mRS 6) — n (%)‡ | 17 (40.5) | 12 (57.1) | 5 (23.8) | 0.058 |

### Patient Characteristics

Median age was 74.0 years (IQR 62.5–80.5) overall and did not differ significantly between the active and remote cancer groups (70.0 vs. 76.0 years; *p* = 0.135; Table 1).

Solid tumors accounted for 39 of 43 malignancies (90.7%); all 4 hematologic malignancies (multiple myeloma, chronic lymphocytic leukemia, Hodgkin lymphoma, and diffuse large B-cell lymphoma) occurred in the active cancer group (18.2% vs. 0.0%; *p* = 0.108). In the active cancer group, the most common primaries were gastrointestinal adenocarcinomas (n = 7, including 4 pancreatic), lung (n = 3), prostate (n = 3), and gynecologic (n = 3) cancers, whereas the remote cancer group consisted mostly of prostate (n = 8), skin (n = 4), and breast (n = 3) cancers. Metastatic disease was present in 14 of 22 patients with active cancer (63.6%). Prior chemotherapy (36.4% vs. 33.3%; *p* = 1.000) and radiation therapy (31.8% vs. 52.4%; *p* = 0.223) were similar between groups, whereas prior immunotherapy was documented only in the active cancer group (22.7% vs. 0.0%; *p* = 0.049) (Table 1).

### Stroke Presentation and Baseline Clinical Characteristics

Median admission NIHSS was 12.0 (IQR 7.5–18.5) and did not differ significantly between the active and remote cancer groups (12.0 [IQR 6.0–15.0] vs. 14.0 [IQR 9.0–21.0]; *p* = 0.155). Anterior circulation occlusions predominated (38/43, 88.4%), and 5 patients (11.6%) had posterior circulation occlusions (PCA, n = 3; basilar, n = 2). Proximal occlusions (ICA, M1, or basilar) were present in 25 patients (58.1%) and more distal occlusions (M2–M4, ACA, or PCA) in 17 (39.5%); in one patient, no discrete occlusion site was identified. Eight patients (18.6%) had ICA occlusions, including tandem and terminus occlusions. Occlusion location did not differ significantly between the active and remote cancer groups (posterior circulation 13.6% vs. 9.5%, *p* = 1.000; proximal occlusion 50.0% vs. 66.7%, *p* = 0.358; ICA 18.2% vs. 19.0%, *p* = 1.000; Table 1).

### Platelet count and anti-thrombotic therapy on presentation

Median platelet count was 210.0 × 10^3^/µL (IQR 156.5–252.0) and was lower in the active than in the remote cancer group (166.0 vs. 227.0 × 10^3^/µL; *p* = 0.045); all three patients with platelet counts below 100 × 10^3^/µL had active cancer. Antithrombotic therapy had been prescribed before presentation in 20 patients (46.5%), with similar rates in the active and remote cancer groups (45.5% vs. 47.6%; *p* = 1.000). Two patients were not adherent to prescribed anticoagulation at presentation, one of them because of recent hematuria, and aspirin was being held in one patient; the duration of interruption was not documented.

### Thrombolysis and Thrombectomy Procedure

Tenecteplase was administered in 10 patients (23.3%) and less frequently in the active than in the remote cancer group (9.1% vs. 38.1%; *p* = 0.034). Time from last known well to groin puncture, available for 34 patients (17 per group), did not differ significantly between the active and remote cancer groups (median 7.8 vs. 4.6 hours; *p* = 0.389; Table 2). Among the 18 patients punctured within 6 hours of last known well, TNK was given to 1 of 8 (12.5%) with active and 7 of 10 (70.0%) with remote cancer (*p* = 0.025; with a 4.5-hour threshold, 0 of 5 vs. 4 of 7, *p* = 0.081). The median number of thrombectomy passes was 2 (IQR 1–3) overall and did not differ significantly between groups (2.5 vs. 2.0; *p* = 0.101), and a stentriever was used in 54.5% versus 28.6% of patients (*p* = 0.124; Table 2).

### Outcomes

#### Primary outcome

Ninety-day follow-up was available for 42 patients; one patient with active cancer lacked a 90-day mRS. A favorable functional outcome (mRS 0–2) was achieved by 12 patients (28.6%): 5 of 21 (23.8%) with active cancer and 7 of 21 (33.3%) with remote cancer (OR 0.63, 95% CI 0.13–2.94; *p* = 0.734).

#### Secondary outcomes

The 90-day mRS distribution did not differ significantly between the active and remote cancer groups (median 6.0 [IQR 3.0–6.0] vs. 4.0 [IQR 2.0–5.0]; *p* = 0.126; Table 2). Among the 42 patients with a documented final TICI grade, successful reperfusion (TICI 2b–3) was achieved in 35 (83.3%), with similar rates in the active and remote cancer groups (18/21, 85.7% vs. 17/21, 81.0%; *p* = 1.000). Median hospital length of stay was 9.0 days (IQR 4.5–15.0) and was similar between groups (7.5 vs. 11.0 days; *p* = 0.488).

#### Safety outcomes

Ninety-day mortality was 40.5% overall and was numerically higher in the active than in the remote cancer group (12/21, 57.1% vs. 5/21, 23.8%; OR 4.11, 95% CI 0.96– 20.24; *p* = 0.058). ICH occurred in 6 patients (14.0%): 4 (18.2%) with active and 2 (9.5%) with remote cancer (OR 2.08, 95% CI 0.26–25.61; *p* = 0.664).

Among the 12 patients with active cancer who died within 90 days, 6 had gastrointestinal adenocarcinomas (pancreatic, n = 3; multiple gastrointestinal primaries with pancreatic and hepatic involvement, n = 1; rectal, n = 1; appendiceal/cecal, n = 1), 2 had lung cancer, and 1 each had ovarian cancer, prostate cancer, prostate cancer with recurrent urothelial carcinoma, and diffuse large B-cell lymphoma; 9 (75.0%) had metastatic disease (Table 3). At the time of stroke, 3 of these patients were receiving chemotherapy, 3 had systemic therapy planned but not yet started, 5 were not receiving cancer-directed therapy, and treatment status was not documented in 1. In an exploratory post hoc comparison, all 6 patients with active gastrointestinal adenocarcinoma and available follow-up died, compared with 6 of 15 (40.0%) with other active malignancies (*p* = 0.019). The 9 survivors with active cancer had prostate cancer (n = 2), hematologic malignancies (n = 3), glioblastoma, and lung, vulvar, and endocervical cancers (n = 1 each).

**Table 3.** Primary Malignancy, Cancer-Directed Therapy, and 90-Day Outcome in Patients with Active Cancer (n = 22) Patients are listed by 90-day vital status. 5-FU = fluorouracil; FOLFOX = folinic acid, fluorouracil, and oxaliplatin; R-CHOP = rituximab, cyclophosphamide, doxorubicin, vincristine, and prednisone; mRS = modified Rankin Scale. *Pulmonary nodules and vertebral lesions concerning for metastatic disease were identified but not further evaluated.

| Primary malignancy | Metastatic | Cancer-directed therapy at time of stroke | 90-day mRS |
|---|---|---|---|
| Died within 90 days (n = 12) |  |  |  |
| Pancreatic adenocarcinoma | Yes | None | 6 |
| Pancreatic adenocarcinoma | Yes | Planned (5-FU/liposomal irinotecan), not started | 6 |
| Pancreatic adenocarcinoma with hepatic involvement | Yes | Planned (FOLFOX), not started | 6 |
| Colon and gastric cancer with pancreatic and hepatic involvement | Yes | Not documented | 6 |
| Appendiceal/cecal cancer with hepatic involvement | Yes | FOLFOX | 6 |
| Rectal adenocarcinoma (stage IIIB) | No | Fluorouracil | 6 |
| Lung cancer (stage IV) | Yes | None | 6 |
| Non-small cell lung cancer (stage IV) | Yes | None | 6 |
| Ovarian cancer (stage III) | Yes | Bleomycin, etoposide, cisplatin | 6 |
| Prostate cancer | No | None | 6 |
| Prostate cancer with recurrent urothelial carcinoma of the ureter | Yes | None | 6 |
| Diffuse large B-cell lymphoma | No | Planned (R-CHOP), not started | 6 |
| Alive at 90 days (n = 9) |  |  |  |
| Lung adenocarcinoma (stage IV) | Yes | None | 0 |
| Vulvar squamous cell carcinoma (stage IV) | Yes | Not documented | 1 |
| Chronic lymphocytic leukemia | No | Acalabrutinib | 1 |
| Prostate cancer (stage IV) | Yes | Androgen receptor inhibitor (darolutamide) | 2 |
| Endocervical carcinoma (stage IIIC1) | Yes | Pembrolizumab, carboplatin, paclitaxel, bevacizumab | 2 |
| Multiple myeloma | No | Maintenance bortezomib and lenalidomide | 3 |
| Glioblastoma (CNS WHO grade 4) | No | None | 3 |
| Hodgkin lymphoma | No | Not documented | 4 |
| Prostate cancer | No* | None | 4 |
| 90-day outcome not available (n = 1) |  |  |  |
| Pancreatic adenocarcinoma (stage IV) | Yes | None | — |

## Discussion

In this single-center cohort, the proportion of patients achieving functional independence at 90 days, our primary outcome, did not differ significantly between those with active and remote cancer (23.8% vs. 33.3%). Ninety-day mortality was more than twice as high in patients with active cancer (57.1% vs. 23.8%), although this difference approached but, did not reach statistical significance (OR 4.11, 95% CI 0.96–20.24; *p* = 0.058), and the wide confidence interval reflects the small sample. This excess mortality occurred despite similar presenting NIHSS scores, similar rates of successful reperfusion, and similar thrombectomy procedural characteristics, suggesting that the poor prognosis of active cancer-associated LVO may be driven more by the underlying oncologic disease burden than by the stroke itself or the adequacy of revascularization.

These findings are consistent with and extend a growing body of literature documenting the poor prognosis of cancer-associated stroke treated with endovascular therapy. A 2022 systematic review and meta-analysis by Duan et al. encompassing six studies and 3,657 patients demonstrated that active cancer was associated with significantly higher 90-day mortality compared to patients without active cancer (OR 3.87; 95% CI 2.64–5.68) and lower rates of favorable functional outcome (OR 0.47; 95% CI 0.35–0.65), while rates of successful recanalization (OR 1.24; 95% CI 0.90–1.72) and symptomatic ICH did not differ significantly between groups [6]. The technical reperfusion rates in our cohort, 83.3% overall achieving TICI 2b or higher, with no significant difference between active (85.7%) and remote (81.0%) cancer groups, closely mirror these meta-analytic findings and reinforce the now well-established principle that mechanical thrombectomy is technically feasible in cancer patients and achieves recanalization at rates comparable to the broader LVO population.

A multicenter registry study by Shalabi, Sacagiu, and colleagues comparing 84 patients with active cancer to 70 with cancer in remission among 154 total EVT-treated LVO patients found that in-hospital mortality was doubled in active cancer patients (28% vs. 14%, *p* = 0.04) and 90-day mortality was 38% in the active group versus 21% in remission [7], a gradient similar in direction to ours, with the higher absolute mortality in our active cancer group plausibly reflecting its high proportion of metastatic disease (63.6%). Similarly, analysis of the Italian Registry of Endovascular Treatment in Acute Stroke (IRETAS) by Letteri et al. confirmed no difference in TICI 2b–3 rates between cancer and non-cancer patients (74% vs. 75%;*p* = 0.84) and found that the 3-month mortality rate was lowest among patients whose LVO stroke occurred more than two years after their initial cancer diagnosis (25%) compared to those within the first year (45%) or one to two years (50%; *p* = 0.02), a time-dependent relationship consistent with the survival advantage seen in our remote cancer group [8] [9].

Metastatic malignancy at the time of stroke likely contributes to poor prognosis through multiple intersecting pathways: ongoing systemic disease progression, cancer-associated cachexia and immunosuppression, limited physiologic reserve, and the frequent decision to transition goals of care toward comfort-focused management once an acute neurologic event is superimposed on a terminal oncologic trajectory. This interpretation is supported by a 2026 multicenter study by Kim et al., which identified metastatic disease and markers of hypercoagulability as independent predictors of death despite successful recanalization in 153 patients with active cancer and EVT-eligible LVO [10], a finding that highlights how systemic oncologic factors, rather than the stroke treatment itself, drive the trajectory of these patients. The pathophysiologic substrate underpinning this heightened thrombotic and mortality risk is well characterized under the framework of Trousseau syndrome: tumor cells overexpress tissue factor and shed tissue factor-bearing procoagulant microparticles and inflammatory cytokines into the circulation, activating endothelial cells, initiating the coagulation cascade, and promoting thrombin generation and fibrin deposition in a systemic prothrombotic state [11] [12]. Large cohort data corroborate the clinical severity of this state, with active cancer conferring a 91% higher 12-month mortality (adjusted HR 1.91; 95% CI 1.50–2.43) and a 68% higher risk of cerebrovascular recurrence (sub-distribution HR 1.68; 95% CI 1.22–2.31) compared to non-cancer stroke patients [13].

In our cohort, deaths among patients with active cancer clustered in gastrointestinal adenocarcinomas: all six such patients with available follow-up died, including the three with metastatic pancreatic adenocarcinoma, despite technically successful or near-successful recanalization, compared with 6 of 15 patients with other active malignancies (Table 3). Although this post hoc observation requires confirmation, it suggests that tumor type may carry prognostic information beyond active versus remote status. In contrast, we found no consistent relationship between cancer-directed therapy at the time of stroke and survival, as 8 of the 12 decedents were not yet receiving cancer-directed treatment. Pancreatic cancer–associated stroke is thought to differ mechanistically from stroke in the setting of most other solid tumors. Beyond the tissue factor–driven activation of the coagulation cascade shared by many malignancies, pancreatic and other mucin-producing gastrointestinal adenocarcinomas shed abnormally glycosylated mucins into the circulation that bind platelet P-selectin and leukocyte L-selectin, rapidly generating platelet-rich microthrombi without requiring thrombin generation [14]. This selectin–mucin pathway offers a plausible explanation for the disseminated, multiterritory embolic infarcts characteristic of Trousseau syndrome, for the reported failure of vitamin K antagonists and direct oral anticoagulants to prevent recurrent events, and for the relative efficacy of heparin, which also blocks selectin binding [12, 14]. If confirmed in larger cohorts, this distinct biology would argue for considering tumor type, and not only metastatic status, in prognostication and secondary prevention after thrombectomy. Notwithstanding the grim prognosis of active cancer patients as a group, it is important to acknowledge that almost a quarter of patients, 5 of 21 (23.8%) with available follow-up, achieved a favorable functional outcome (mRS 0-2) at 90 days. This finding, while numerically lower than the 33.3% favorable outcome rate observed in the remote cancer group, demonstrates that meaningful functional recovery is possible even in the setting of active malignancy, and should inform individualized decision-making rather than reflexive exclusion from thrombectomy. This aligns with guidance from the broader literature: a large registry study found that among cancer patients with LVO stroke occurring more than two years after their cancer diagnosis, 90-day mortality was 25% and more than half of survivors achieved functional independence, a trajectory resembling our remote cancer cohort. Current societal guidelines continue to recommend thrombectomy in select patients using published trial criteria, which historically excluded patients with concurrent malignancy; our data, alongside the accumulating literature, support the need for cancer patients to be evaluated individually for thrombectomy candidacy rather than excluded categorically on the basis of diagnosis alone. The significantly lower rate of TNK administration in patients with active cancer (9.1% vs. 38.1%; *p* = 0.034) likely reflects cancer-related contraindications to thrombolysis: three patients with active cancer had platelet counts below 100 × 10^3^/µL, three had been prescribed anticoagulation, and structural gastrointestinal malignancy associated with bleeding, common in this group, is itself considered a contraindication. Later presentation did not appear to account for this difference: time from last known well to groin puncture did not differ significantly between groups, and among patients punctured within 6 hours of last known well, TNK was still given to 1 of 8 patients with active cancer versus 7 of 10 with remote cancer (*p* = 0.025). Of the seven early-presenting patients with active cancer who did not receive TNK, four had a documented factor that commonly leads to thrombolysis being withheld (platelet count below 100 × 10^3^/µL, n = 2; prescribed apixaban, n = 1; recent septic embolic stroke, n = 1). ICH occurred in 18.2% of patients with active cancer and 9.5% of those with remote cancer (*p* = 0.664). Thrombocytopenia, endothelial dysfunction, and tumor-related vascular fragility have been proposed as mechanisms of hemorrhage in this population; however, none of the six patients with ICH in our cohort had a platelet count below 100 × 10^3^/µL, and only one was anticoagulated. Prior studies have reported excess hemorrhage after EVT in active cancer [4], whereas meta-analytic data suggest that the difference in symptomatic ICH may not be significant across pooled cohorts (OR 1.09; 95% CI 0.61–1.97) [6]. Because single-center cohorts of this size are inherently underpowered for safety outcomes, pooling of individual patient data across centers will be needed to estimate hemorrhagic risk precisely in this population.

Stentriever use was numerically more common in the active cancer group (54.5% vs. 28.6%; *p* = 0.124), but this was operator dependent and has no clinical significance. One theoretical explanation is thrombus composition: thrombi retrieved from patients with active cancer are platelet-rich and erythrocyte-poor [15], a composition generally considered more resistant to aspiration, which may prompt earlier use of stentrievers or combined techniques. The number of passes (median 2.5 vs. 2.0) and hospital length of stay (median 7.5 vs. 11.0 days) did not differ significantly between groups, suggesting broadly similar procedural effort and inpatient resource utilization regardless of cancer status.

## Limitations

Several limitations of this study merit acknowledgment. The sample size of 43 patients, while representative of the clinical volume at a single academic center over an 18-month period, limits statistical power, particularly for the solid versus hematologic malignancy subanalysis, where only 4 hematologic patients preclude any formal inferential conclusions. The retrospective, registry-based design introduces the possibility of ascertainment bias, incomplete documentation of cancer staging or treatment status, and inconsistent follow-up in patients who died or were transferred to hospice care. The 90-day mRS data were missing for one patient, and NIHSS at discharge was incompletely captured in several cases, limiting the granularity of functional recovery assessment. Several variables of interest were not systematically captured, including inflammatory markers, ICH subtype and symptomatic status, in-hospital mortality, and the reasons for withholding thrombolysis or selecting a particular thrombectomy device. Classification of cancer as active or remote relied on retrospective chart review, and in a cohort of this size, misclassification of even a few patients could materially change between-group estimates. Last-known-well time was unavailable for 9 patients, and because hospital arrival times were not recorded, time to groin puncture served only as a surrogate for presentation within the thrombolysis window. Additionally, the absence of a cancer-free control group precludes direct comparison of thrombectomy outcomes against the general LVO population and does not allow calculation of the excess risk attributable to malignancy per se. Future prospective, multicenter studies and pooled individual-patient data analyses are needed to better risk-stratify cancer patients presenting with LVO, identify those most likely to benefit from thrombectomy, and guide post-procedural antithrombotic strategies to reduce recurrent stroke risk in this vulnerable population.

## Conclusion

In summary, this registry provides a contemporaneous, real-world description of cancer-associated LVO stroke treated with mechanical thrombectomy at a single academic center. The cohort is characterized by older age, predominantly solid tumor histology, high rates of antithrombotic use at presentation, and predominantly moderate-to-severe stroke at onset. The most clinically relevant finding is the numerically higher 90-day mortality associated with active malignancy, concentrated among patients with gastrointestinal adenocarcinoma, despite technical reperfusion success. These data reinforce that thrombectomy is technically feasible in cancer patients, and that functional recovery, though less common than in the general stroke population, remains possible for a meaningful minority. Outcome in this population appears to be determined more by the underlying oncologic disease trajectory than by the reperfusion procedure, a reality that must be candidly incorporated into shared decision-making conversations with patients and families at the time of presentation.

## Data Availability

The deidentified data that support the findings of this study are available from the corresponding author upon reasonable request, subject to institutional review board approval and a data use agreement. The data are not publicly available because they contain protected health information.

